# Combining forensic psychiatric judgment and machine learning to predict reoffending: A proof-of-principle study

**DOI:** 10.64898/2026.12.23.26371382

**Authors:** David Popovic, Elif Sarisik, Maximilian Wertz, Aeonie Ramsay, Marina Tona, Clara Vetter, Madeleine Kassar, Lukas Stütz, Tabea Nenov-Matt, Wiem Idoudi, Peter Falkai, Norbert Nedopil, Cornelis Stadtland, Nikolaos Koutsouleris, Kolja Schiltz

**Affiliations:** Max Planck Institute of Psychiatry, 80804 Munich, Germany; Department of Psychiatry and Psychotherapy, LMU University Hospital, 80336 Munich, Germany; International Max Planck Research School for Translational Psychiatry, 80804 Munich, Germany; Institute of Psychiatry, Psychology & Neuroscience, King’s College London, London SE5 8AF, United Kingdom; South London and Maudsley NHS Foundation Trust, London SE5 8AZ, United Kingdom; kbo-Isar-Amper-Klinikum, Hospital for Forensic Psychiatry and Psychotherapy, 84416 Taufkirchen (Vils), Germany; German Center for Mental Health (DZPG), Munich–Augsburg partner site, 80336 Munich, Germany

**Author notes:** David Popovic and Elif Sarisik contributed equally to this work. Nikolaos Koutsouleris and Kolja Schiltz contributed equally to this work. Correspondence to David Popovic, MD, PhD Managing Senior Physician Max Planck Institute of Psychiatry Kraepelinstr. 2-10 80804 Munich.

**Keywords:** forensic psychiatry, recidivism, clinical judgment, machine learning, risk assessment

## Abstract

**Background:** When forensic psychiatrists advise on release from prison or secure care, they must judge the risk of future violence from an individual case history. We investigated when and how a machine learning model could enhance clinical judgment.

**Methods:** In the discovery sample, forensic psychiatrists assessed 396 people charged with an offense to determine criminal responsibility. We trained a model using 216 features from their reports. We applied it to an independent sample of 134 people assessed by psychiatrists for release or less restrictive conditions following conviction or court-ordered placement. This replication sample comprised prisoners, forensic inpatients, patients receiving substance use treatment and people in preventive detention. The outcome was reconviction for a violent offense over five years at risk in the community. In replication, we also counted sexual offenses.

**Results:** Eight of 216 features met both stability and statistical significance criteria. Retraining on these eight features preserved balanced accuracy in discovery (68.6% vs 68.1%). In replication, the eight-feature model and psychiatrists achieved similar balanced accuracy (66.4% vs 67.6%). The model had higher sensitivity (86.4% vs 72.7%) and lower specificity (46.4% vs 62.5%). We retrospectively compared two decision sequences. A model-first strategy that deferred to the psychiatrist when model votes differed achieved 67.7% balanced accuracy. A psychiatrist-first strategy that deferred to the model only for the 15 uncertain prognoses achieved 70.7%. Compared with counting uncertain prognoses as positive, this sequence reduced false positives by seven and increased specificity to 68.8% with sensitivity unchanged at 72.7%. Balanced accuracy was highest among forensic inpatients (81.3%, four events in 52 patients).

**Conclusions:** This cybernetic approach to forensic risk assessment uses clinical uncertainty to determine when to seek a second opinion from a model. Prospective studies should test whether it enhances clinical judgment while preserving human oversight and professional responsibility for each release recommendation.

## Introduction

When forensic psychiatrists advise on release from prison or a secure hospital, they must weigh two risks. An underestimated risk of violence can leave others exposed to harm. An overestimated risk can prolong restrictions on a person’s liberty and divert support from others who need it. Reoffending also affects victims’ families and the services responsible for rehabilitation [1]. Across jurisdictions reporting two-year outcomes after release from prison, 18–55% of people were reconvicted of any offense [2]. In England and Wales, reoffending over one year by the 2016 offender sample carried an estimated £18.1 billion in economic and social costs, including £4.2 billion for violent reoffending by adults [3]. These estimates include physical and emotional harm to victims as well as costs to services [3, 4].

Research on antisocial behavior [5] and the prediction of violence [6, 7] has produced a range of instruments for assessing risk [8]. Some concern violent [9] or sexual [10] offending, and others were designed for specific populations, including young people [11] and women [12]. Structured assessments generally predict outcomes more accurately than unaided clinical judgment [13, 14], yet their errors matter. In a meta-analysis of 30 samples, Fazel and colleagues found that violence risk instruments distinguished only moderately well between people who subsequently offended violently and those who did not (median area under the receiver operating characteristic curve, 0.72) [15]. The median positive predictive value was 41% and the median negative predictive value was 91% [15]. In a second meta-analysis, Fazel and colleagues found poor to moderate predictive performance when independent researchers evaluated instruments used at sentencing [16]. Forensic psychiatrists also consider psychiatric symptoms, substance use, and social circumstances. Associations with violent reoffending vary across diagnoses [17] and across the interpersonal, affective, and antisocial features of psychopathy [18, 19].

Supervised machine learning offers a way to examine these characteristics together and potentially enhance individualized risk assessment [20]. In psychiatry, machine learning has already been extensively used and studied in the early identification of bipolar disorder [21], the course of major depression [22], and the transition to psychosis [23, 24]. Applications to reoffending have also been studied [25]. Yet for a forensic psychiatrist, the accuracy of a model in isolation answers only part of the clinical question. In one secure-care service, consultant forensic psychiatrists and a risk tool agreed on which patients were at low versus higher risk in 53 of 84 discharges [26]. Such disagreements raise a practical question. If two sources of information make different errors, when should each guide the prediction?

We designed this proof-of-principle study around three questions. First, could a machine learning model trained on routine forensic records predict who would be reconvicted of a violent offense after returning to the community? Second, how did its predictions compare with the judgments of trained forensic psychiatrists who had assessed the same people? Third, could combining expert and model predictions in sequence improve on either alone? Such sequential approaches, sometimes called cybernetic workflows, have been studied in other areas of psychiatry [23, 27].

We trained the model on 216 candidate sociodemographic, clinical, and criminological characteristics from 396 criminal responsibility assessments in Munich (the discovery sample). We then retrained it on eight characteristics consistently associated with the outcome to create a sparse, efficient model. The independent replication sample comprised 134 people in prison, in forensic psychiatric hospitals or substance-use treatment, or in preventive detention. A trained forensic psychiatrist had assessed each person for release or a change in restrictions. We compared the recorded prognosis and the eight-feature model’s prediction against register-confirmed violent or sexual reconviction over five years at risk in the community.

We tested two ways of combining those predictions (Fig 1). Under Psychiatrist Prediction First, ratings of 1 or 2 on the five-point Likert scale indicated an unfavorable prognosis and ratings of 4 or 5 a favorable prognosis. Only a rating of 3, which we classified as uncertain, triggered use of the eight-feature model. Under Machine Prediction First, we used the model’s prediction when all its votes agreed and the forensic psychiatrist’s rating when they differed. We compared both sequences with each source alone, overall and by setting, including patients being considered for a transition from secure forensic care.

**Fig 1.**
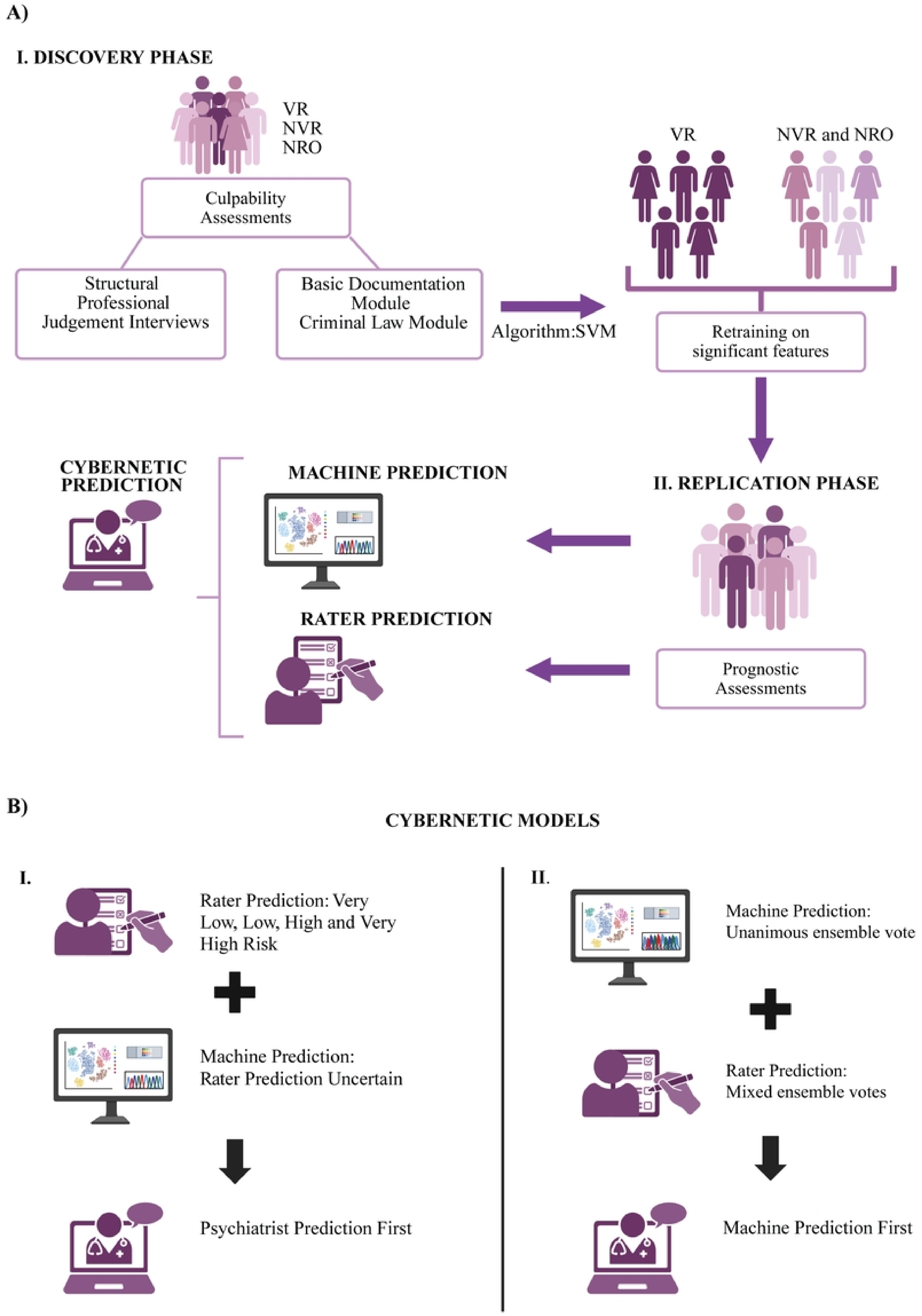
Study design and human–machine decision rules. (A) Discovery and replication samples. The support vector machine (SVM) was trained on structured assessment data and retrained on significant features. (B) The clinician-led sequence used the eight-feature model only for an uncertain rating of 3 (“Rater Prediction Uncertain”). The machine-led sequence used the eight-feature model when its votes were unanimous and the forensic psychiatrist’s prediction otherwise. VR, violent reoffending. NVR, nonviolent reoffending. NRO, no reoffending. *OpenAI Codex (GPT-6) assisted with figure preparation*.

## Methods

This study followed the Transparent Reporting of a Multivariable Prediction Model for Individual Prognosis or Diagnosis Using Artificial Intelligence (TRIPOD+AI) reporting guideline [28] (S1 Appendix, Table S8).

### Study design and population

We used a discovery sample for model training and an independent replication sample for validation. The discovery sample comprised 396 individuals who had been charged with violent or non-violent offenses and referred for comprehensive forensic psychiatric evaluations to assess criminal responsibility. These evaluations took place between 1987 and 1995 at the Ludwig Maximilian University in Munich, Germany. The evaluations were conducted by licensed forensic psychiatrists and resulted in detailed written reports [29].

The replication sample consisted of 134 individuals who had previously undergone criminal responsibility assessments and were now being re-evaluated for forensic risk. They included prisoners, forensic inpatients (people hospitalized under Section 63 of the German Criminal Code), people receiving substance-use treatment (Section 64), and people in preventive detention (Section 66). In each case, forensic psychiatrists conducted standardized risk assessments to evaluate eligibility for release or modification of restrictions. These evaluations took place between 1999 and 2011 and were likewise documented in written reports.

We extracted 216 sociodemographic, psychiatric, and criminological variables from case records. Only the replication sample included a prognosis of future violence from the assessing forensic psychiatrist. We coded these judgments from the written reports on a five-point Likert scale. Ratings of 1 and 2 indicated very unfavorable and rather unfavorable prognoses, respectively, and ratings of 4 and 5 indicated rather favorable and very favorable prognoses. We classified a rating of 3 (moderate) as uncertain for the decision rules.

We assessed reconviction over five years at risk in the community. For participants who were reconvicted, time to the first qualifying reconviction could be shorter. Reoffending outcomes were derived from the Federal Central Criminal Register and operationalized as reconvictions (Fig 1A). For all 134 people in the replication analysis, we linked the recorded prognosis, model prediction, placement and register outcome (S1 Appendix).

### Baseline measures

The forensic psychiatric documentation system (FPDS) [29] was used to collect sociodemographic and psychiatric information. The FPDS includes a “general module”, with 110 items, and a “crime module” with 82 items (S1 Appendix). The Psychopathy Checklist–Revised (PCL-R) [30] was used to assess the construct of psychopathy along two factors (interpersonal and social deviance) and four facets (interpersonal, affective, lifestyle, antisocial). The PCL-R has been reported to have good predictive validity in predicting general and violent recidivism in offenders [31], as well as non-violent and violent recidivism [32].

### Outcome measures

The outcome was a new conviction recorded in the Federal Central Criminal Register during five years at risk in the community. In the discovery sample, the outcome was a violent reconviction, as defined in the historical study [33, 34]. In the replication sample, we included convictions classified in the register data as violent or sexual. Of the 22 people meeting this definition, 19 had a reconviction classified as violent and three as sexual. The comparison group included 90 people without a reconviction and 22 with a nonviolent, nonsexual reconviction.

## Machine learning pipeline

We trained a class-weighted linear support vector machine (LIBSVM C-SVC) in NeuroMiner 1.1.0 using MATLAB R2022a. Both levels of nested fivefold cross-validation were repeated ten times. A forward search evaluated 216 candidate features. We selected features whose weights showed both consistent direction across folds (false discovery rate–adjusted P < 0.05) and a cross-validation ratio with an absolute value above 2 [35]. We then refitted the model on the eight selected features with further feature selection disabled and applied it to the replication sample. We classified each participant by the sign of the median support vector machine decision value. S1 Appendix details preprocessing, tuning, and the feature inventory. A link to the NeuroMiner documentation is provided under Data and code availability.

## Human–machine decision rules

Psychiatrist Prediction First retained the clinician’s prediction for unfavorable ratings (1 or 2) and favorable ratings (4 or 5). Only an uncertain rating (3) triggered use of the eight-feature model. For Machine Prediction First, the eight-feature model generated 2,500 votes for each person across repeated fits. We used the model’s prediction if all votes agreed and the psychiatrist’s prediction otherwise. We verified both rules against the recorded predictions for all 134 people in the replication sample (Fig 1).

## Statistical analysis

Balanced accuracy (BAC), the mean of sensitivity and specificity, was defined as the optimization criterion for the machine learning models and the main metric for comparison between machine and human decision making. For the psychiatrist alone, we treated an unfavorable or uncertain prognosis (ratings 1–3) as a positive prediction of violent or sexual reconviction and a favorable prognosis (ratings 4–5) as a negative prediction. The same coding applied when Machine Prediction First used the psychiatrist’s rating (S1 Appendix, Table S1). For each of 100 bootstrap samples from the replication sample, we calculated sensitivity, specificity, and balanced accuracy for each of the four approaches using the same resampled participants. We compared the distributions of the estimates with a Kruskal–Wallis test and used Dunn rank comparisons for pairwise differences (S1 Appendix, Tables S10 and S11).

For the machine models, we calculated the area under the receiver operating characteristic curve (AUC) using continuous median decision scores oriented toward the event. For the clinical and combined rules, we used binary predictions. In the replication sample and each setting with events, we used one-sided exact permutation tests of BAC against chance. We held predictions and the number of events fixed and included all outcome assignments yielding at least the observed BAC. We also compared Platt-scaled model outputs across samples and placement groups (S1 Appendix, Fig S1 and Table S9).

We also examined the clinician-led sequence at the participant level by linking the outcome, clinical rating, and eight-feature model prediction for each of the 134 people in the replication sample. Exact binomial intervals [36] for outcome-specific switches gave a conservative 95% interval for the paired difference in balanced accuracy (S1 Appendix). This analysis describes uncertainty across individuals. The bootstrap rank tests compare distributions of estimates that reuse those individuals.

### Ethics and informed consent

The Ethics Committee at Ludwig Maximilian University of Munich approved the study. We accessed the records and datasets for research between August 2022 and July 2025. Documented access dates included 30/08/2022 and 18/07/2025. Authors who reviewed the original reports had access to identifying information during data collection. The authors had no access to information that could identify individual participants during the analysis.

## Results

### Group-level characteristics

The discovery sample comprised 396 people, of whom 65 (16.4%) had a violent reconviction within five years at risk. In the replication sample, 22 of 134 people (16.4%) had a violent or sexual reconviction. Mean age at assessment was 34.6 years (SD 12.4) in the discovery sample and 43.6 years (SD 11.4) in the replication sample. The corresponding proportions were 82.6% and 97.0% for men and 44.7% and 88.8% for a violent index offense (Table 1 and S1 Appendix, Tables S3–S6).

**Table 1.** Sociodemographic, clinical and criminological characteristics of the discovery sample.

| **Characteristic** | **All<br>(N = 396)** | **VR<br>(N = 65)** | **NRO<br>(N = 219)** | **NVR<br>(N = 112)** | **χ<sup>2</sup>** | **FDR P** |
|---|---|---|---|---|---|---|
| **Sociodemographic Information** |  |  |  |  |  |  |
| Age (Evaluation) | 34.60 (12.38) | 28.55 (8.89) | 37.06 (13.29) | 33.31 (10.9) | 23.43 | 2.94E-05 |
| Age at index offense | 33.37 (12.02) | 27.62 (8.8) | 35.63 (12.81) | 32.29 (10.75) | 21.76 | 5.64E-05 |
| Age (First delinquency) | 25.65 (11.79) | 18.51 (5.15) | 29.26 (13.03) | 23.59 (9.84) | 42.96 | 4.20E-09 |
| Gender (Male, %) | 82.58 | 96.92 | 77.17 | 84.82 | 14.14 | 2.04E-03 |
| Marital Status (Married, %) | 19.29 | 4.62 | 25.81 | 15.18 | 16.13 | 8.10E-04 |
| **Psychiatric Information** |  |  |  |  |  |  |
| Number of admissions to psychiatry | 0.79 (1.31) | 0.64 (1.35) | 0.73 (1.23) | 0.98 (1.42) | 5.96 | 0.07 |
| GAF Score (Examination) | 34.84 (30.17) | 32.47 (30.56) | 36.2 (30.77) | 33.58 (28.99) | 1.06 | 0.60 |
| GAF Score (Crime) | 31.63 (28.11) | 31.02 (29.04) | 32.27 (28.58) | 30.75 (27.01) | 0.23 | 0.89 |
| Organic, including symptomatic, mental disorders (%) | 6.06 | 10.77 | 6.39 | 2.68 | 4.82 | 0.11 |
| Mental disorders due to psychoactive substance use (%) | 31.82 | 29.23 | 26.48 | 43.75 | 10.42 | 0.01 |
| Schizophrenia, schizotypal and delusional disorders (%) | 9.6 | 3.08 | 10.05 | 12.50 | 4.32 | 0.13 |
| Mood disorders (%) | 8.08 | 3.08 | 8.68 | 9.82 | 2.75 | 0.28 |
| Disorders of adult personality and behavior (%) | 22.73 | 30.77 | 17.35 | 28.57 | 8.18 | 0.03 |
| No diagnosis (%) | 32.83 | 33.85 | 38.81 | 20.54 | 11.26 | 7.17E-03 |
| **Criminological Information** |  |  |  |  |  |  |
| Time at risk (Months) | 81.35 (62.28) | 20.75 (15.44) | 129.34 (40.29) | 22.67 (17.55) | 292.97 | 8.68E-63 |
| Index Violent Crime (%) | 44.70 | 60.00 | 46.12 | 33.04 | 12.50 | 4.35E-03 |
| Number of victims | 1.56 (1.91) | 2.11 (2.26) | 1.37 (1.62) | 1.6 (2.17) | 9.05 | 0.02 |
| Single or serial offender (serial offender, %) | 41.41 | 56.92 | 30.14 | 54.46 | 25.78 | 1.13E-05 |
| Single or group offender (group offender, %) | 21.46 | 35.38 | 18.26 | 19.64 | 9.02 | 0.02 |
| Number of previous offenses: none (%) | 37.63 | 20.00 | 49.32 | 25.00 | 28.96 | 2.64E-06 |
| Number of previous offenses: one (%) | 10.35 | 4.62 | 13.70 | 7.14 | 6.19 | 0.06 |
| Number of previous offenses: 2-5 (%) | 23.48 | 30.77 | 17.81 | 30.36 | 8.79 | 0.02 |
| Number of previous offenses: 5-10 (%) | 14.39 | 21.54 | 9.59 | 19.64 | 9.30 | 0.02 |
| Number of previous offenses: >10 (%) | 12.88 | 18.46 | 8.68 | 17.86 | 7.73 | 0.03 |
| **Psychopathy Checklist-Revised** |  |  |  |  |  |  |
| PCL Facet 1 - Interpersonal | 2.35 (2.14) | 3.09 (2.2) | 2.08 (2.1) | 2.44 (2.1) | 12.17 | 4.82E-03 |
| PCL Facet 2 - Affective | 3.87 (2.45) | 5.13 (2.32) | 3.45 (2.46) | 3.94 (2.26) | 24.72 | 1.71E-05 |
| PCL Facet 3 - Lifestyle | 5.12 (2.83) | 6.5 (2.44) | 4.45 (2.83) | 5.64 (2.66) | 30.86 | 1.19E-06 |
| PCL Facet 4 - Antisocial | 3.47 (2.69) | 5.42 (2.76) | 2.75 (2.27) | 3.75 (2.82) | 45.51 | 1.60E-09 |
| PCL Factor 1 - Psychopathic personality traits | 6.21 (4.07) | 8.22 (3.76) | 5.53 (4.08) | 6.38 (3.85) | 22.59 | 4.06E-05 |
| PCL Factor 2 - Social deviance | 8.6 (4.93) | 11.89 (4.74) | 7.22 (4.53) | 9.39 (4.75) | 46.08 | 1.60E-09 |
| PCL Total Score | 15.59 (8.8) | 21.16 (8.37) | 13.35 (8.35) | 16.73 (8.29) | 40.59 | 1.10E-08 |

The discovery sample is shown overall and by five-year outcome. VR, violent reconviction; NRO, no reconviction; NVR, nonviolent reconviction. Continuous variables are means (SD). Other values are percentages. χ<sup>2</sup> and false discovery rate (FDR)–adjusted P values are from the original omnibus tests across outcome groups. GAF, Global Assessment of Functioning. PCL-R, Psychopathy Checklist–Revised. The replication sample and between-sample comparisons are reported in S1 Appendix, Tables S4–S6.

In the discovery sample, mean observed time at risk was 81.35 months (SD 62.28). It was 20.75 months (SD 15.44) among people with a violent reconviction, 22.67 months (SD 17.55) among those with a nonviolent reconviction, and 129.34 months (SD 40.29) among those without reconviction. For the two reconviction groups, these values describe time to reconviction. The replication sample had a mean observed time at risk of 111.04 months (SD 44.38).

In the discovery sample, the outcome groups differed in age at first delinquency, index offense, and evaluation, and in the proportion married (Table 1). Differences in previous psychiatric admissions (P = 0.07) and social functioning at the index offense (P = 0.89) or evaluation (P = 0.60) did not reach significance. In replication, age at first delinquency also differed across outcome groups (P = 0.023). The corresponding means were 15.64 years for violent reoffenders, 18.70 for nonviolent reoffenders, and 24.27 for people without reconviction. Compared with the discovery sample, the replication sample was older at evaluation, with a higher proportion of men, married individuals, people with a violent index offense, and people with previous psychiatric admissions (S1 Appendix, Tables S4 and S5).

Within the discovery sample, people with a violent reconviction were younger at first delinquency (mean 18.51 years) than those with no reconviction (29.26 years) or a nonviolent reconviction (23.59 years). The proportion with a violent index offense was 60.00%, 46.12%, and 33.04%, respectively. Mean Psychopathy Checklist–Revised (PCL-R) total scores in the same groups were 21.16, 13.35, and 16.73. Group differences extended across all four PCL-R facets (Table 1).

### Prediction by the machine learning models

Starting with 216 characteristics from routine assessments, the full machine learning model identified 40 of the 65 people who were subsequently reconvicted of a violent offense. It also correctly identified 247 of the 331 people who had no such reconviction. Giving these two outcomes equal weight yielded a balanced accuracy of 68.1%, with 61.5% sensitivity, 74.6% specificity, and an AUC of 0.75 in the discovery sample. To determine how much of this information the model needed, we examined which features consistently carried weight in the same direction across training folds. Eight met both the weight and sign-consistency criteria. Previous violent offending (cross-validation ratio [CVR] 3.58), a stranger as the main victim (2.09), and hostility in the family of origin (3.32) contributed toward a prediction of violent reoffending. Being married at assessment (−4.21), being older when one’s biological father died (−2.64), older age at assessment (−4.24) and at first offense (−2.82), and female sex (−4.09) contributed in the opposite direction (Fig 2A and 2B, S1 Appendix, Table S7).

**Fig 2.**
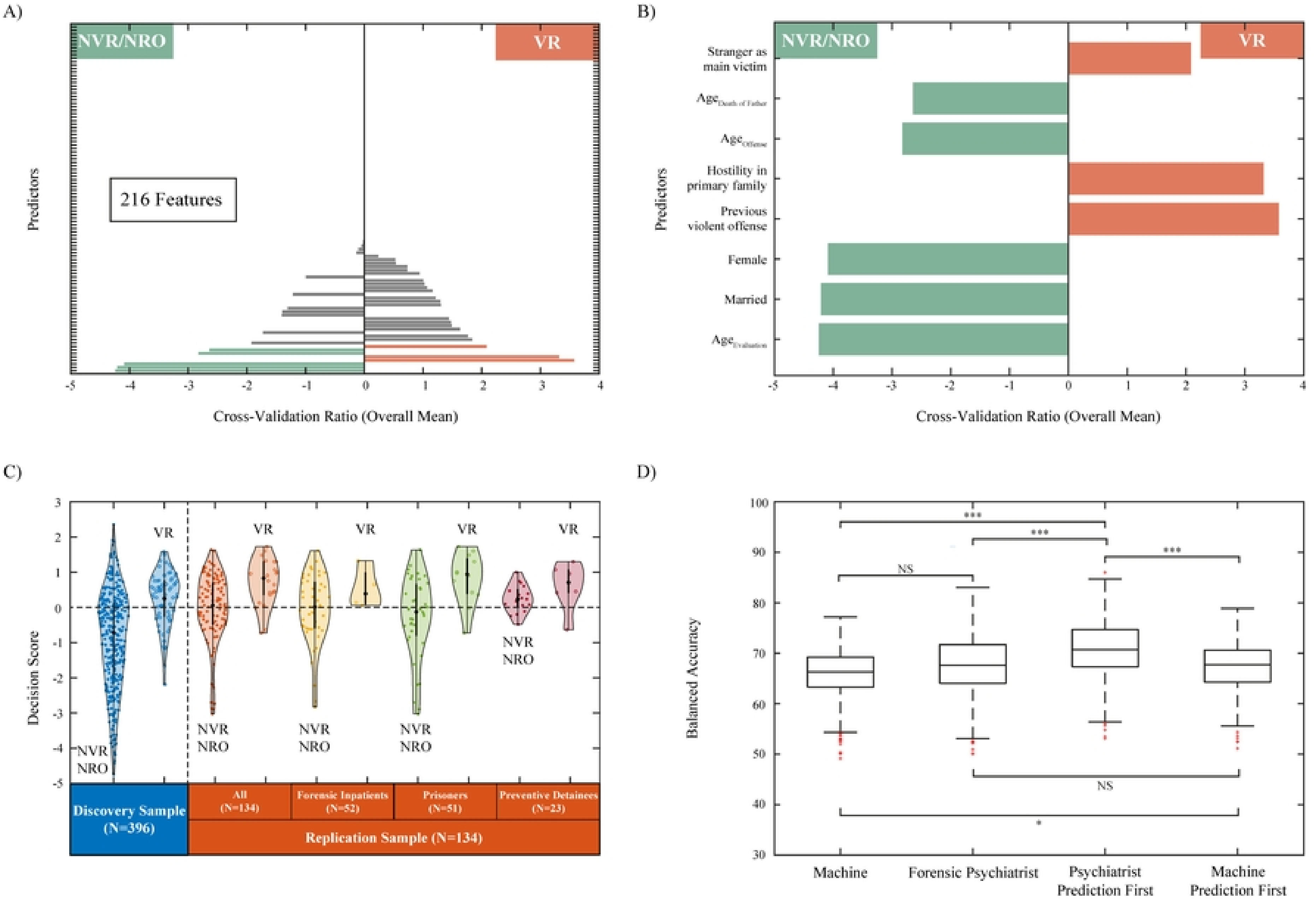
Machine learning models and comparison with forensic psychiatric predictions. (A) Cross-validation ratios for 216 candidate features. (B) Eight features retained for the eight-feature model. Age at offense denotes age at first offense. (C) Decision scores by sample and placement. “All” includes the 134 participants in the replication sample. (D) Balanced accuracy across 100 bootstrap resamples. Brackets and stars denote rank comparisons across resamples of the same participants. In these resamples, Psychiatrist Prediction First had higher balanced accuracy than the forensic psychiatrist alone, the eight-feature model alone, and Machine Prediction First (S1 Appendix, Tables S10 and S11). *OpenAI Codex (GPT-6) assisted with figure preparation*.

We retrained the model using only these eight features. In the discovery sample, the eight-feature model identified 44 of 65 people with a violent reconviction and 230 of 331 without one (BAC 68.6%, sensitivity 67.7%, specificity 69.5%, AUC 0.76). Applied to the replication sample, it identified 19 of 22 people with a violent or sexual reconviction and 52 of 112 without one (BAC 66.4%, P = 0.0031 against chance, sensitivity 86.4%, specificity 46.4%, AUC 0.74). Balanced accuracy was 74.0% among forensic inpatients, 69.9% among prisoners, and 53.4% among people in preventive detention (Table 2).

**Table 2.** Performance of the prediction approaches by sample and setting.

| **Model and sample** | **TP/FN/TN/FP** | **BAC (%)** | **Sens. (%)** | **Spec. (%)** | **PPV (%)** | **NPV (%)** | **AUC (95% CI)** | **P** |
|---|---|---|---|---|---|---|---|---|
| **Machine models in the discovery sample (N=396)** |  |  |  |  |  |  |  |  |
| Full model | 40/25/247/84 | 68.1 | 61.5 | 74.6 | 32.3 | 90.8 | 0.75 (0.70-0.81) | <0.001 |
| Eight-feature model | 44/21/230/101 | 68.6 | 67.7 | 69.5 | 30.3 | 91.6 | 0.76 (0.71-0.82) | <0.001 |
| **Eight-feature model in the replication sample** |  |  |  |  |  |  |  |  |
| Replication (N=134) | 19/3/52/60 | 66.4 | 86.4 | 46.4 | 24.1 | 94.5 | 0.74 (0.64-0.84) | 0.0031 |
| Forensic inpatients (N=52) | 4/0/23/25 | 74.0 | 100 | 47.9 | 13.8 | 100 | 0.69 (0.45-0.93) | 0.0877 |
| Prisoners (N=51) | 10/2/22/17 | 69.9 | 83.3 | 56.4 | 37.0 | 91.7 | 0.80 (0.67-0.93) | 0.0167 |
| Preventive detainees (N=23) | 5/1/4/13 | 53.4 | 83.3 | 23.5 | 27.8 | 80.0 | 0.73 (0.50-0.95) | 0.6083 |
| **Forensic psychiatrist alone** |  |  |  |  |  |  |  |  |
| Replication (N=134) | 16/6/70/42 | 67.6 | 72.7 | 62.5 | 27.6 | 92.1 | 0.68 (0.54-0.81) | 0.0024 |
| Forensic inpatients (N=52) | 4/0/26/22 | 77.1 | 100 | 54.2 | 15.4 | 100 | 0.77 (0.49-1.05) | 0.0552 |
| Prisoners (N=51) | 8/4/33/6 | 75.6 | 66.7 | 84.6 | 57.1 | 89.2 | 0.76 (0.58-0.93) | 0.0014 |
| Preventive detainees (N=23) | 4/2/5/12 | 48.0 | 66.7 | 29.4 | 25.0 | 71.4 | 0.48 (0.21-0.75) | 0.7608 |
| **Psychiatrist Prediction First** |  |  |  |  |  |  |  |  |
| Replication (N=134) | 16/6/77/35 | 70.7 | 72.7 | 68.8 | 31.4 | 92.8 | 0.71 (0.58-0.84) | 0.0004 |
| Forensic inpatients (N=52) | 4/0/30/18 | 81.3 | 100 | 62.5 | 18.2 | 100 | 0.81 (0.55-1.07) | 0.0270 |
| Prisoners (N=51) | 8/4/35/4 | 78.2 | 66.7 | 89.7 | 66.7 | 89.7 | 0.78 (0.62-0.95) | 0.0003 |
| Preventive detainees (N=23) | 4/2/6/11 | 51.0 | 66.7 | 35.3 | 26.7 | 75.0 | 0.51 (0.23-0.79) | 0.6662 |
| **Machine Prediction First** |  |  |  |  |  |  |  |  |
| Replication (N=134) | 19/3/55/57 | 67.7 | 86.4 | 49.1 | 25.0 | 94.8 | 0.68 (0.55-0.81) | 0.0015 |
| Forensic inpatients (N=52) | 4/0/22/26 | 72.9 | 100 | 45.8 | 13.3 | 100 | 0.73 (0.44-1.02) | 0.1012 |
| Prisoners (N=51) | 11/1/24/15 | 76.6 | 91.7 | 61.5 | 42.3 | 96.0 | 0.77 (0.60-0.94) | 0.0013 |
| Preventive detainees (N=23) | 4/2/5/12 | 48.0 | 66.7 | 29.4 | 25.0 | 71.4 | 0.48 (0.21-0.75) | 0.7608 |

TP, FN, TN, and FP denote true positives, false negatives, true negatives, and false positives. BAC denotes balanced accuracy, Sens. and Spec. denote sensitivity and specificity, and PPV and NPV denote positive and negative predictive values. AUC denotes the area under the receiver operating characteristic curve. Normal approximation intervals can extend above 1. P values test BAC against chance. In replication, tests were exact, one-sided, and unadjusted. S1 Appendix reports results for substance-use treatment (Table S2) and comparisons between approaches (Tables S10 and S11).

The median Platt-scaled scores were similar for the full and eight-feature models in the discovery sample (57.39% and 53.14%, P = 0.706) and for the eight-feature model in the discovery and replication samples (53.14% and 53.06%, P = 0.196). In the replication sample, the medians were 55.42% among prisoners, 56.21% among forensic inpatients, and 48.79% among people in preventive detention (Kruskal–Wallis χ² = 1.47, P = 0.481, S1 Appendix, Fig S1 and Table S9).

### Prediction by trained forensic psychiatrists

Only the replication sample had individual prognoses recorded by trained forensic psychiatrists. They identified 16 of the 22 people with a subsequent violent or sexual reconviction and 70 of the 112 without one (BAC 67.6%, P = 0.0024 against chance, sensitivity 72.7%, specificity 62.5%). Compared with the eight-feature model, the forensic psychiatrists detected three fewer people with a subsequent reconviction of this kind and correctly classified 18 more people without one. The difference in balanced accuracy was not significant (P = 0.07, Table 2 and S1 Appendix, Table S11).

The forensic psychiatrists’ balanced accuracy was 77.1% among forensic inpatients, 75.6% among prisoners, and 48.0% among those in preventive detention. Among prisoners, they correctly classified 33 of the 39 people without a subsequent violent or sexual reconviction, compared with 22 for the eight-feature model. They identified eight of 12 people with such a reconviction, compared with ten for the model (Table 2).

### Comparison of the four prediction approaches

Of the four approaches, Psychiatrist Prediction First achieved the highest balanced accuracy in the replication sample (BAC 70.7%, sensitivity 72.7%, specificity 68.8%). The corresponding values were 67.7%, 86.4%, and 49.1% for Machine Prediction First, 67.6%, 72.7%, and 62.5% for the forensic psychiatrist alone, and 66.4%, 86.4%, and 46.4% for the eight-feature model alone. Across 100 bootstrap resamples, balanced accuracy differed among the four approaches (Kruskal–Wallis χ² = 42.45, P = 3.21 × 10⁻⁹). In these resamples, Psychiatrist Prediction First ranked above the forensic psychiatrist alone (P = 4.75 × 10⁻⁴), the eight-feature model alone (P = 6.19 × 10⁻¹⁰), and Machine Prediction First (P = 2.31 × 10⁻³). Machine Prediction First also ranked above the eight-feature model (P = 0.02) and had similar balanced accuracy to the forensic psychiatrist alone (P = 1.00) (Fig 2D and S1 Appendix, Tables S10 and S11).

For 119 of the 134 people, the forensic psychiatrist had given a favorable or unfavorable prognosis. The clinician-led sequence kept those judgments. For the 15 people with an uncertain rating, the eight-feature model supplied the prediction. This sequence correctly classified seven additional people without a subsequent violent or sexual reconviction and detected the same 16 people with one. The paired difference in balanced accuracy was 3.1 percentage points (conservative 95% interval, −7.9 to +6.7). In the reverse sequence, the eight-feature model returned a unanimous vote for 56 people and the forensic psychiatrist’s rating determined the prediction for the other 78.

### Prediction across forensic settings

Among forensic inpatients, the clinician-led sequence achieved 81.3% balanced accuracy (100% sensitivity, 62.5% specificity). All four approaches identified the four people subsequently reconvicted of a violent or sexual offense. The clinician-led sequence correctly classified 30 of the other 48 patients, compared with 26 for the psychiatrist alone (specificity 54.2%). Among prisoners, balanced accuracy reached 78.2% with the clinician-led sequence. It identified the same eight of 12 people with a subsequent violent or sexual reconviction as the psychiatrist alone, while specificity increased from 84.6% to 89.7%. Among people in preventive detention, the clinician-led sequence identified four of six people with such a reconviction and six of 17 without one (BAC 51.0%). For the machine-led sequence, balanced accuracy was 72.9% among forensic inpatients, 76.6% among prisoners and 48.0% among people in preventive detention. None of the eight people in substance-use treatment had a violent or sexual reconviction, so sensitivity and balanced accuracy could not be estimated for that setting (Table 2 and S1 Appendix, Table S2).

## Discussion

The value of a second opinion may depend on when it is sought. Compared with the clinical rule, the model produced 18 more false positives on its own but seven fewer when reserved for uncertain prognoses, with no additional missed events. Forensic psychiatrists advising on release weigh the risk of future violence against the harm of unnecessarily restricting a person’s liberty. We asked how patterns across past cases might help them judge that risk in an individual case. In the discovery sample, a model using eight routinely recorded features retained the predictive accuracy of the model trained on 216 candidate characteristics. In the independent replication sample, the eight-feature model and forensic psychiatrists achieved similar balanced accuracy, and the most accurate of the four approaches used the model only when the psychiatrist’s prognosis was uncertain.

Over a five-year at-risk period, our machine learning model distinguished violent reoffenders from non-reoffenders and non-violent reoffenders with a BAC of 68.1% in the discovery sample. Prior machine learning studies have reported results for recidivism prediction in individuals with schizophrenia (accuracy 70.6–81.7%) [37], sexual offenders (AUC 0.65–0.71) [38], and youth offenders (accuracy 65%) [39]. Differences in populations and performance measures limit direct comparisons. In our discovery sample, retraining on eight stable features preserved performance (BAC 68.6%). The features were age at assessment, marital status at assessment, sex, age at first offense, previous violent offending, whether the main victim was a stranger, hostility in the family of origin, and age when the biological father died.

Several selected features, including younger age, being unmarried, and previous violence, have also been associated with reoffending in other populations [40–42]. Comparable tools draw on demographic and criminal history variables, although their performance varies when tested in new settings [16, 43]. Mental illness and early adversity have also been linked to reoffending [44–49]. Their limited representation among the eight selected features describes this sample and modeling procedure. Diagnoses and life circumstances may still inform treatment or identify risks that a model trained on these records cannot capture. For example, a history of violence remains the same after treatment. What a clinician needs to know at discharge is whether the circumstances in which violence occurred are likely to recur and how the proposed care plan would address them.

The replication sample allowed a direct comparison with trained forensic psychiatrists who had assessed the same people for release or a change in restrictions. The eight-feature model and the psychiatrists achieved balanced accuracies of 66.4% and 67.6%, respectively. The model detected three more people with a subsequent violent or sexual reconviction and raised 18 more false alarms. Its higher sensitivity (86.4% vs 72.7%) came at the cost of lower specificity (46.4% vs 62.5%).

How could eight features approach the accuracy of a trained forensic psychiatrist with access to interviews and a detailed case history? Age and prior violence may capture patterns shared by many people, while a fuller history adds detail that can be difficult to weight consistently [50]. Additional details may repeat information the evaluator already has, while a vivid but weakly predictive detail may receive disproportionate weight. The emotions evoked during an extended interview might also influence which observations the evaluator finds most compelling [51]. We measured neither cognitive load nor emotional responses, so their contribution to the judgments in this study remains unknown. A further possibility is that changes in treatment, supervision, or support after release influence what happens over five years and are difficult for either source to foresee at assessment. Whatever the explanation, these findings challenge us to understand which parts of a forensic assessment improve prediction and how to make better use of them. One way to test this would be to ask clinicians to update their prognosis as interview findings and information about treatment response become available, then examine when those updates improve accuracy.

Assessing criminal responsibility requires looking back at a person’s mental state at the time of an alleged offense, whereas assessing readiness for release requires looking ahead to life in the community. Despite differences in referral purpose, case mix, and outcome definition, the eight-feature model discriminated almost as well in replication as in discovery (AUC 0.74 vs 0.76). At the same decision threshold, sensitivity increased from 67.7% to 86.4%, while specificity fell from 69.5% to 46.4%. Features such as age at first offense and prior violence may therefore capture patterns of risk shared across forensic populations, even though the balance of missed events and false alarms at a given threshold needs to be established for each population.

Studies of violence risk instruments have examined how well a recorded score predicts subsequent offending [15, 16]. Here we could also ask when a model prediction might add to a forensic psychiatrist’s assessment. By linking each adult’s recorded forensic psychiatric opinion to a model prediction and the subsequent register outcome, we could compare two ways of deciding whose prediction to use when judging the same person. This extends prior work on recidivism prediction [25] by testing the order of the two assessments directly.

The order in which the two predictions were used changed the balance of errors. The eight-feature model identified 19 of the 22 people with a subsequent violent or sexual reconviction, but only 19 of its 79 positive predictions corresponded to one (24.1%). Starting with the forensic psychiatric assessment reduced the number of positive predictions to 51, of which 16 (31.4%) corresponded to such a reconviction. The clinician-led sequence had the highest balanced accuracy of the four approaches (70.7%). Why did the clinician-led sequence perform best? It retained 119 favorable or unfavorable prognoses. The clinical rule alone counted all 15 uncertain ratings as positive. The eight-feature model classified seven of those 15 people as negative, and none of the seven had a recorded violent or sexual reconviction during follow-up. Used alone, the model raised more false alarms than the psychiatrists. Consulted only after an uncertain prognosis, it reduced them.

What might seven fewer false alarms mean for a clinical service? A team reviewing a patient for leave could use a favorable second opinion to revisit the reasons for continued restrictions. The team would still need to establish how the patient had responded to treatment and what support would be available outside the hospital. Our comparison concerns predictions. The records cannot tell us whether any of these seven people spent longer in secure care because of their prognosis, or whether the care they received helped prevent violence.

Starting with the forensic psychiatric assessment yielded fewer false alarms than the forensic psychiatrist alone among prisoners and forensic inpatients. Among the 52 forensic inpatients, the clinician-led sequence reached 81.3% balanced accuracy. All four approaches identified the same four people with a subsequent violent or sexual reconviction. The sequence correctly classified 30 of the other 48 patients, compared with 26 for the clinical rule alone. Its apparent advantage in this setting therefore came entirely from fewer false alarms. Among the 23 people in preventive detention, only six had such a reconviction. These small numbers limit comparisons across settings.

External validations of OxRec and FoVOx assessed the accuracy of predictions after release [43, 52]. How such predictions influence clinical judgment remains an open question. Combining human and machine predictions does not consistently improve on the stronger source across decision tasks [53]. In psychosis prediction, one sequential approach combined clinical and cognitive measures with expert judgment, drawing on genetic or brain imaging information when an individual prediction called for further assessment [23]. The forensic psychiatrists in our study never saw the model’s prediction. We therefore know which classifications would have changed under each rule, but we do not know how a psychiatrist would have responded to a second opinion.

A prospective trial could randomize cases with uncertain prognoses to review with or without model input and document which recommendations changed and why. For someone being considered for release, the same prediction might prompt an offer of extra support in one service and a recommendation for tighter restrictions in another. Marital status and a recorded criminal history may reflect unequal access to support or differences in policing as well as individual circumstances [16, 41]. Before a model influences decisions about liberty or treatment, its errors need to be examined across groups and settings. A forensic psychiatrist who seeks a second opinion would still need to explain why it changed or confirmed the recommendation and take responsibility for that judgment [8, 54].

### Limitations

The discovery and replication samples came from one region of Germany, served different referral purposes, and predate current forensic practice. Differences in legal systems, treatment, and supervision may affect how well these findings generalize. The assessments lacked biological and neurocognitive measures and contained limited information on rehabilitation and support after release.

Only 22 people in the replication sample had a violent or sexual reconviction, and only four participants were women. The estimates are therefore imprecise, particularly by placement, and cannot establish whether the approaches perform equitably across demographic groups. Register outcomes depend on detection, prosecution, and time in the community. A conviction captures only part of the violence that may have occurred.

An uncertain rating (3) indicated a moderate prognosis. We had no separate measure of the psychiatrist’s confidence. Selecting the eight features across discovery folds may make the internal performance estimate optimistic. The significant rank comparisons describe repeated resamples of the same 134 people. The participant-level interval for the difference in balanced accuracy includes both a loss and a gain. With only 15 uncertain ratings, independent samples are needed to determine how often the model might miss a subsequent violent or sexual reconviction in this group. Unanimous votes indicate consistent predictions by the eight-feature model. Absolute risk requires separate evaluation.

### Conclusion

In this proof-of-principle study, the eight-feature model predicted five-year reoffending about as accurately as forensic psychiatrists. Combining clinical judgment with the model yielded the highest balanced accuracy when psychiatrists assessed the case first and the model supplied the prediction only for an uncertain rating. These findings call for prospective studies of how cybernetic workflows can improve forensic risk assessment while preserving clinical oversight and human control over each recommendation.

## Use of artificial intelligence

The study design, original data analysis and initial manuscript draft were completed without generative AI. OpenAI ChatGPT assisted with earlier editing. OpenAI Codex (GPT-6) assisted with language editing, literature searches, source comparisons, figure preparation, and code for exact permutation tests and statistical checks using aggregate and pseudonym-linked data. Quantitative results were checked against archived study outputs and recorded ratings. The aggregate calculations can be reproduced with S1 Code. The authors are responsible for the content and verification of the manuscript.

## Data and code availability

The individual-level data contain sensitive psychiatric and criminal justice information. Public release could allow individuals to be identified from combinations of clinical and legal characteristics. Researchers may request de-identified data from David Popovic or the Division of Forensic Psychiatry, LMU University Hospital, Nußbaumstraße 7, 80336 Munich, Germany. Data can be shared on request subject to applicable ethical and data protection requirements. The article and S1 Appendix report aggregate results. S1 Code reproduces classification metrics, uncertainty intervals, and exact replication P values from aggregate counts. NeuroMiner is available at https://neurominer-git.github.io/NeuroMiner/intro.html. The fitted study model is not included in the supporting files.

## Author contributions

D.P., E.S., N.N. and K.S. designed the study. D.P., E.S., M.W., A.R., M.T., L.S., T.N.-M., P.F., N.N., N.K., C.S. and K.S. acquired, analyzed or interpreted data. E.S. and D.P. performed the statistical analysis. E.S., D.P. and A.R. drafted the manuscript. W.I., C.V., M.K., M.W., P.F., N.N., N.K., C.S. and K.S. critically revised it. D.P., P.F., N.K. and K.S. obtained funding. P.F., N.K., N.N. and K.S. provided administrative, technical or material support. P.F., N.N., N.K., C.S. and K.S. supervised the study. D.P., E.S., C.S. and K.S. had full access to the data and take responsibility for their integrity and the accuracy of the analyses.

## Competing interests

N.K. is a named inventor on US patent 10,463,313 B2 for adaptive pattern recognition in psychosis risk modeling. As a member of Spring Health’s Scientific Advisory Board, he advised on tools for predicting treatment outcomes in depression and psychosis. He held no equity and received no compensation for this work. P.F. reports research support or honoraria for lectures or advisory activities from Boehringer Ingelheim, Janssen, Lundbeck, Otsuka, Recordati, and Richter. The other authors report no competing interests.

## Supporting information

**S1 Appendix.** Supplementary methods, model score distributions, Tables S1–S11 and the TRIPOD+AI reporting checklist.

**S1 Code.** Python code for classification metrics, uncertainty intervals, the paired BAC difference, and exact permutation tests against chance in the replication sample.

## Notes

### Competing Interest Statement

I have read the journal's policy and the authors of this manuscript have the following competing interests: N.K. is a named inventor on US patent 10,463,313 B2 for adaptive pattern recognition in psychosis risk modeling. As a member of Spring Health’s Scientific Advisory Board, he advised on tools for predicting treatment outcomes in depression and psychosis. He held no equity and received no compensation for this work. P.F. reports research support or honoraria for lectures or advisory activities from Boehringer Ingelheim, Janssen, Lundbeck, Otsuka, Recordati, and Richter. The other authors report no competing interests.

### Author Declarations

The Ethics Committee at Ludwig Maximilian University of Munich approved the study. Separate informed consent for research was not required for either cohort because the study involved a retrospective analysis of anonymized records. We accessed the records and datasets for research between August 2022 and July 2025. Documented access dates included 30 August 2022 and 18 July 2025. Authors who reviewed the original reports had access to identifying information during data collection. The authors had no access to information that could identify individual participants during the analysis.

